# Protocol for a stepped-wedge cluster randomised controlled trial and process evaluation of a co-designed cultural health program for Indigenous adults in New South Wales, Australia

**DOI:** 10.64898/2026.12.06.26369801

**Authors:** Aryati Yashadhana, Anthony Zwi, Brooke Brady, Brett Biles, Craig Sinclair, Jonathan Kingsley, Michelle O’Leary, Miri (Margaret) Raven, Nellie Pollard-Wharton, Stephanie M. Topp, Ted Fields, Warren Foster, The Gaawaadhi Gadudha Research Collaborative

## Abstract

**Background:** Cultural health centres the interdependent relationships between Country, people and culture as integral to Indigenous health and wellbeing. Despite growing evidence of the benefits of participation in cultural practices and activities on Country, few studies have evaluated cultural health programs using randomised controlled trial (RCT) methodologies. The Gaawaadhi Gadudha Trial aims to evaluate the effectiveness of a co-designed cultural health program in improving cultural health and social and emotional wellbeing (SEWB) among Indigenous adults in New South Wales, Australia.

**Methods:** This protocol describes a cohort stepped-wedge cluster randomised trial (SW-CRT) with an embedded mixed-methods process evaluation. Four clusters across two study regions will receive an eight-week cultural health program, governed and delivered by Yuwaalaraay, Gamilaraay and Yuin-Djirringanj cultural knowledge holders. A minimum of 120 participants will be recruited, with participant-reported outcomes assessed at six timepoints over 14 months. Primary outcomes are cultural knowledge and practice (GG-CHM). Secondary outcomes include psychological distress (Kessler-5), depression (PHQ-9), and social and emotional empowerment and wellbeing (GEM). Linear mixed-effects models will assess program effects, while a process evaluation will examine implementation, fidelity, acceptability and contextual influences.

**Conclusion:** The Gaawaadhi Gadudha Trial will generate evidence on the effectiveness of Indigenous cultural health programs in improving cultural health and social and emotional wellbeing, while examining how Indigenous cultural governance and RCT methodologies can be integrated to maintain cultural integrity and scientific rigour.

**Strengths & limitations:**

- To our knowledge, this is the first randomised controlled trial to evaluate the effectiveness of an Indigenous cultural health program in Australia
- The trial integrates Indigenous cultural governance within a randomised controlled trial paradigm, supported by an embedded mixed-methods process evaluation examining implementation, fidelity and contextual influences.
- Changes in cultural health, psychological distress, depressive symptoms, and social and emotional empowerment will be assessed using culturally relevant participant reported outcome measures.
- The relatively small number of clusters may affect statistical precision, which will be addressed through appropriate small-sample corrections
- Extended waiting periods associated with the stepped-wedge design and substantial programme commitments may affect participant retention.

## 1. Background

Aboriginal and Torres Strait Islander (herein respectfully Indigenous) ‘cultural health’ is defined as the interwoven relationships between three key elements: (a) Country—including lands, waters, skies and all entities within; (b) Culture—encompassing identity, language and knowledges enacted through engagement with Country and cultural practices, and (c) Indigenous People— and their freedoms and abilities to maintain connections to Culture and Country.^1–3^ These concepts are used throughout and capitalised to refer to these definitions. Cultural health challenges disease and deficit centred approaches, by recognising Culture and Country as critical to Indigenous health.^2^ While cultural health shares a relational and holistic understanding of health and wellbeing with Indigenous conceptualisations of SEWB,^4^ it explicitly recognises the health of Country and Culture in their own right, positioning People, Country and Culture as equally integral and interdependent elements of a living system.^1,3^ Cultural health is associated with improved physical health,^5^ and SEWB,^1,3,6^ the latter of which has been steadily declining among Indigenous people in Australia.^7^ A recent review found that engagement in cultural practices on Country, traditional language use, ceremony and cultural knowledge transmission is consistently associated with improved SEWB, resilience, identity, belonging and healing among Indigenous people.^1^ The 2025 Preventing Suicides of First Nations People report also identified connection to culture and Country as essential to improved SEWB and suicide prevention.^3^

Despite growing evidence supporting cultural health,^1,3,8^ the mechanisms through which cultural practice influences health outcomes remain inadequately documented in health research and policy. First, the therapeutic benefits of cultural health initiatives depend on how they are designed, governed and delivered. Previous research from our group the Gaawaadhi Gadudha Research Collaborative,^3,8^ highlights the importance of leadership and governance by cultural knowledge holders, and Elders with deep knowledge of Country, language, and cultural protocol/law.^3^ This is particularly important for on-Country initiatives, where therapeutic benefits are closely linked to cultural landscapes. Cultural landscapes are specific places on Country that embody cultural stories, sacredness, protocols, and laws, and are understood as living, relational systems sustained through the intergenerational teaching, learning and enactment of cultural practice and governance.^3,9^

Second, culture-centred initiatives remain underutilised in public health systems and services,^10,11^ where clinical approaches are prioritised. While Aboriginal Community Controlled Health Services (ACCHSs) provide culturally safe clinical care, this differs from activities that specifically support cultural health which often occur on-Country outside conventional health service settings.^1,3,8^ The National Aboriginal and Torres Strait Islander Health Performance Framework (2026) recognised that “cultural health is a critical determinant of wellbeing and should be embedded in all health strategies (Sec 2.14)”.^12^ However, structural support and resourcing remain limited in Australia, unlike Aotearoa New Zealand, where Māori traditional healing practitioner networks and government-funded services have developed since the early 1990s.^10^

Third, despite longstanding evidence within Indigenous knowledge systems, the limited availability of culturally appropriate, validated and quantifiable measures has constrained evidence recognised as ‘rigorous’ within Western health research and policy frameworks. This has hindered evaluation of culture-centred initiatives through randomised controlled trials (RCTs).^2,13,14^ A recent systematic review^14^ found that Indigenous RCTs remain uncommon, and few have combined methodological rigour with strong Indigenous cultural governance.

The Gaawaadhi Gadudha Trial tests a co-designed and culturally governed cultural health intervention (herein referred to as the cultural health program) within an RCT paradigm, building on place-based (e.g., grounded in the knowledge, relationships, practices, and conditions of a specific place) governance from Yuwaalaraay, Gamilaraay, and Yuin-Djirringanj cultural knowledge holders, and previous cultural health research.^1–3,6,15,16^ The trial aims to determine whether participation in a co-designed cultural health program, delivered by cultural knowledge holders (TF, MO, WF), Indigenous language educators and assistants, increases cultural health, and social and emotional empowerment, and reduces psychological distress and depressive symptoms among Indigenous adults, as measured by participant reported outcome measures (PROMS). In doing so, the trial seeks not only to generate evidence recognised within dominant health research and policy frameworks, but also, to examine whether, and in what ways, the methodological and epistemic demands of an RCT paradigm support, constrain or potentially compromise the coherence and cultural integrity of the intervention.

### 1.1 Aims of the study

Operating within an RCT paradigm the study aims to:

a. examine the effectiveness of a co-designed Indigenous cultural health program among Indigenous adults (18+ years) by assessing changes in cultural health, psychological distress, depression, and social and emotional empowerment and wellbeing using validated PROMS;
b. undertake a process evaluation to examine program implementation, participant experiences, fidelity, and contextual factors influencing the delivery and outcomes of the cultural health program; and
c. develop sustainability strategies to support ongoing delivery, scalability, and long-term cultural health resourcing informed by trial and process evaluation findings.

## 2. Methods and design

The Gaawaadhi Gadudha Trial uses a cohort stepped-wedge cluster randomised trial (SW-CRT) design whereby groups of participants (clusters) are randomly assigned to receive the cultural health program at different times, until all clusters have received it (see 2.3). The study will recruit Indigenous adults in the South Coast (Yuin Country) or Northwestern (Gamilaraay Country) regions of New South Wales (NSW), Australia. The study has been approved by the Aboriginal Health and Medical Research Council Human Research Ethics Committee (REF 2257/24) and pre-registered (ACTRN12625000498493). This protocol is reported in line with the Consolidated Standards of Reporting Trials (CONSORT) extension for Stepped Wedge Cluster Randomised Trials (SW-CRT) (Supplementary A).^17^

### 2.1 Cultural governance

Gaawaadhi Gadudha translates to ‘from the river/freshwater to the ocean/saltwater’ in a combination of Gamilaraay and Yuin-Djirringanj languages and represents the cultural connection and collaboration between freshwater (Yuwaalaraay, Gamilaraay) and saltwater (Yuin) cultural knowledge holders (BLINDED). The Gaawaadhi Gadudha Research Collaborative’s (herein the Collaborative) established cultural governance model recognises place-based cultural knowledge holders as leaders in their respective Nations, and centres their authority in research decision making. Within this model, Indigenous cultural knowledge, protocols and governance requirements are upheld, while members of the Collaborative work together to navigate potential tensions arising from the methodological conventions of an RCT paradigm, negotiating approaches that balance cultural authority and methodological rigour (from an RCT perspective).

### 2.2 Setting

There are two study sites, each of which includes a Cultural Health Provider, an Aboriginal Community Controlled Health Service (ACCHS), and access to on-Country sites where cultural health activities can take place (Table 1). Cultural Health Providers are place-based Aboriginal Community Controlled Organisations owned and operated by cultural knowledge holders [BLINDED] (Burruguu Limited)^18^ and [BLINDED] (Tjuringal Limited).^19^ Each study site comprises two clusters (groups receiving the cultural health program together), where Cultural Health Providers lead and coordinate implementation. Participants participate over 14 months, undertaking one of four 8-week cultural health programs.

**Table 1:** Study sites and their characteristics. *Where cultural health program community-based activities occur. ^Where cultural health program on-Country activities occur.

| **Geographic Region** | **Indigenous Nation(s)** | **Cultural Health Provider** | **Community site(s)\*** | **On-Country cultural site(s)^** | **ACCHS** |
|---|---|---|---|---|---|
| North-Western | Yuwaalaraay; Gamilaraay | Burruguu Limited | Tamworth | Narran Lakes Nature Reserve | Tamworth Aboriginal Medical Service;<br>Walhallow Aboriginal Corporation |
| South Coast | Yuin-Djirringanj | Tjuringal Limited | Wallaga Lake | Gulaga National Park | Katungul Aboriginal Corporation |

### 2.3 Study design

PROMS are collected over a 14-month period at six intervals including baseline ( [**Figure 1**). After eligibility screening and informed consent, participants will be assigned to one of two clusters in their study site using stratified random allocation, followed by baseline data collection. Clusters will then be randomised to receive the cultural health program at staggered intervals, with data collection for all participants occurring between the completion of one cluster’s program and the commencement of the next (see [**Figure 1**). Follow-up data will also be collected after all clusters complete the program. The SW-CRT design enables clusters that have not yet received the program to act as controls while ensuring all participants ultimately receive the program. This cluster randomised approach addresses ethical concerns associated with traditional RCT designs involving separate intervention and control arms.^20^ Withholding culturally valued programs due to RCT design conventions may be unacceptable to communities and compromise recruitment, retention, and cultural integrity.^21^

**Figure 1:**
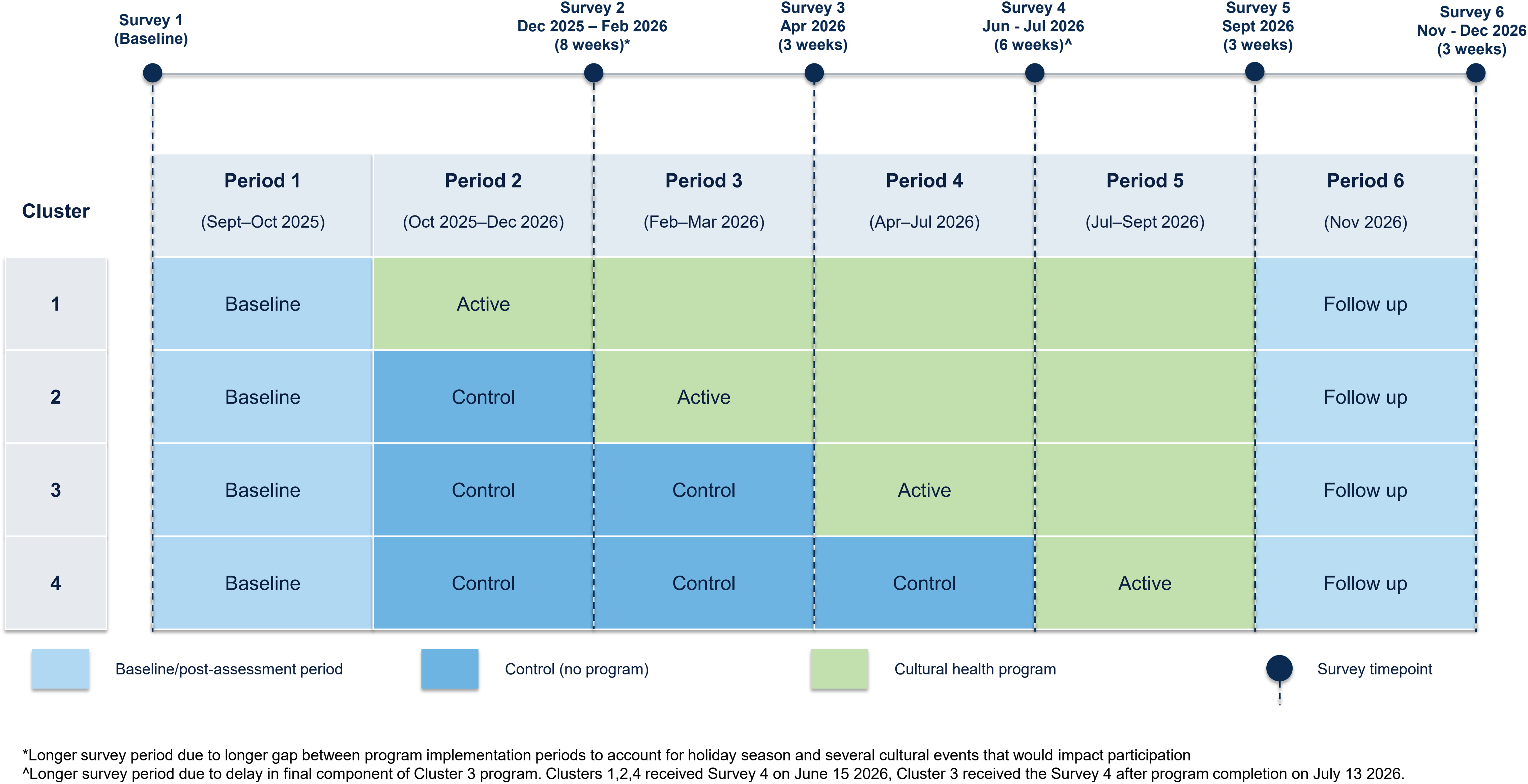
Design and timeline of program implementation and transition between trial clusters and survey periods. The cluster-specific immediate post-program follow up timepoint refers to the first survey timepoint following the delivery of the program to that cluster.

### 2.4 Hypotheses

The key trial hypotheses are that, compared with participants in the control phase, participation in a cultural health program delivered by Cultural Health Facilitators will result in: a) greater cultural health (using the GG-CHM)^22^; b) reduced psychological distress (Kessler-5 scale)^23^ and depressive symptoms (Adapted Patient Health Questionnaire 9-item PHQ-9)^24^; and (c) greater social and emotional empowerment and wellbeing (using the 14-item Growth and Empowerment Measure – GEM; and CORE-12)^25^, at each cluster’s immediate post-program follow-up timepoint. We further hypothesise that: a) improvements in SEWB will be mediated by increases in cultural health; and b) improvements in cultural health will be moderated by participant engagement, as measured by session attendance. The primary measurement timepoint for effectiveness outcomes reflects the hypothesised timing of program effects on participant-reported cultural health and SEWB. The process evaluation will examine implementation feasibility, fidelity, recruitment, engagement, contextual influences and mechanisms of program outcomes to inform translation, scale-up and integration into policy and practice.

### 2.5 Program design

#### 2.5.1 Co-design approach

Between 2024 and the first quarter of 2025 five collaborative workshops, were undertaken with researchers and Cultural Health Providers, alongside consultation meetings with ACCHS and mainstream health representatives to co-design of the cultural health program. Program design was grounded in the collective knowledges and experience of Yuwaalaraay, Gamilaraay and Yuin cultural knowledge holders [BLINDED], evidence from a previous study on the health and wellbeing impact of cultural camps on Country,^3,8^ and a literature review of Indigenous cultural health.^1^ ‘Pillars’ of cultural health were identified by cultural knowledge holders as Country, language, and cultural practices, with foods and medicines identified as key practices. These pillars, informed the program’s core components. Co-design considered the optimal length and delivery of each component, including accessibility, feasibility, recruitment and sustained participation.

#### 2.5.2 Implementation plan & team training

Prior to trial commencement, Cultural Health Providers and the research team developed an implementation plan outlining trial and evaluation procedures. The plan is designed to support consistent delivery of the cultural health program across study sites, while recognising that cultural knowledge and local protocols remain place-based. The plan defines roles (Table 2) and responsibilities for participant recruitment and program delivery.

**Table 2:** Defined roles responsible for implementing the cultural health program.

|  |  |
|---|---|
| **Senior Cultural Health Facilitator** | Cultural leader who holds a recognised position of or Yuin Djirringanj cultural authority. The Senior Cultural Facilitator leads all aspects of program delivery. |
| **Cultural Health Facilitator** | A person who holds a Yuwaalaraay/Gamilaraay or Yuin Djirringanj cultural role/knowledge. The Cultural Health Facilitator delivers program activities under the guidance of a Senior Cultural Health Facilitator. |
| **Assistant Cultural Health Facilitator** | A person who assists in delivering program activities, under the guidance of a Senior Cultural Facilitator or Cultural Facilitator. |
| **Language Educator** | A person experienced in teaching entry level Yuwaalaraay/Gamilaraay or Yuin Djirringanj language. |

**Table 3:** Participant reported outcome measures & demographic data.

|  | **Measure** | **Timepoints** |
|---|---|---|
| **Primary outcome measures** | 20-item Gaawaadhi Gadudha Cultural Health Measure (GG-CHM); Scale 2 (knowledge), Scale 3 (time practising)<sup>22</sup> | 1 (Baseline), 2, 3, 4, 5, 6 (Post/Follow-up) |
| **Secondary outcome measures** | 5-item Kessler-5 scale<sup>23</sup> |  |
|  | 9-item Adapted Patient Health Questionnaire PHQ-9<sup>24</sup> |  |
|  | 14 item Growth and Empowerment Measure – GEM; and CORE-12)<sup>25</sup>, |  |
|  | 10-item Gaawaadhi Gadudha Cultural Health Measure (GG-CHM); Scale 1 (importance)<sup>22</sup> |  |
| **Demographic data** | Indigenous identity; Age; Gender; Income; Housing; Postcode; Transport access; Program location | 1 (Baseline) |

Implementation team members received training in all implementation plan procedures, including participant recruitment, informed consent, data collection and program implementation, with ongoing research team support. Standardised facilitator guides, fidelity monitoring (e.g., activity completion, adaptations, challenges, strengths), and implementation procedures will be used to promote consistency across study sites while maintaining flexibility for culturally grounded delivery. Participant safety will be managed through established adverse event reporting and culturally informed distress management protocols.

### 2.6 Participants

#### 2.6.1 Inclusion and exclusion criteria

Eligible participants are adults aged 18 years or older who self-identify as Indigenous (Aboriginal and/or Torres Strait Islander) and reside within either the Northwestern or South Coast regions of NSW, with confirmation of address. Participants are required to communicate in English, express motivation to strengthen their connection to culture and Country and be willing to commit to 112 hours of community- and on-Country activities (2-3 hours once a week for seven weeks, and one 4-day camp on-Country). They must provide informed consent and complete at least 75% of baseline survey items. All participants are invited to attend the cultural health program, and complete PROMS at baseline and five additional timepoints. Individuals who do not identify as Indigenous, are younger than 18 years, or are unable or unwilling to commit to the program requirements are excluded.

### 2.7 Recruitment

A passive recruitment approach will be taken using an Expression of Interest (EOI) poster tailored to each study site, and shared via Cultural Health Provider and community networks, social media, mainstream health partner networks, local employment services, and university partners. ACCHS partners will share the EOI with their staff for distribution to clients, and also place printed copies in clinic reception areas. The EOI directs potential participants to express interest via email (QR code provided), or phone by contacting a Senior Cultural Health Facilitator (see Table 2).

#### 2.7.1 Screening and informed consent

Individuals expressing interest will receive a brief verbal explanation of the study by a Senior Cultural Health Facilitator or Cultural Health Facilitator. After giving verbal consent, potential participants will undergo eligibility screening (2.6.1). During screening, a Senior Cultural Health Facilitator or Cultural Health Facilitator that they will be randomly allocated to one of two programs in their study site, and must be available for either. Eligible participants will then be invited to an in-person or phone recruitment appointment, where informed consent will be obtained using a secure digital form. Individuals who are ineligible will be informed sensitively.

#### 2.7.2 Randomisation

Randomisation will occur at two levels. First, the sequence in which clusters receive the program will be randomised. To accommodate seasonal and logistical constraints associated with outdoor (on-Country) program activities, randomisation will be restricted so that program delivery in Northwestern NSW will not occur during high temperature months (October–March). Within these constraints, clusters will be randomly assigned to a staggered program implementation sequence, with commencement dates varying according to the trial schedule ( [**Figure 1**). Following informed consent, participants will be randomly allocated to one of two clusters within their respective study sites using a computer-generated randomisation schedule prepared by a researcher independent of participant recruitment. Allocation will be documented before baseline data collection and communicated to Cultural Health Facilitators for program planning. SW-CRT methods require all randomly allocated participants to be recruited prior to any participant receiving the program. However, if recruitment falls short, or loss to follow up affects cluster size, additional participants will be recruited using the EOI process described (2.7) during data collection periods, without randomisation. These participants will be identified as ‘not randomised’ and will complete all PROMs from recruitment until the end of follow up.

### 2.8 Cultural Health Program

Detailed cultural content and program materials are not reported as they constitute Indigenous Cultural and Intellectual Property, and access is managed under cultural governance processes. Consistent with Indigenous rights to maintain, control and protect cultural knowledge,^26,27^ sufficient information is provided to describe the program while respecting cultural authority over knowledge sharing. The Cultural Health Program is an 8-week, co-designed program grounded in Yuwaalaraay, Gamilaraay and Yuin-Djirringanj knowledges. The program is led by Senior Cultural Health Facilitators, and supported by Cultural Health Facilitators, Indigenous Language Educators and assistants. While the overall structure, number, type and length of sessions are standardised across study sites, program content and delivery remain place-based. Activities are delivered according to local cultural protocols, language, knowledges and culturally significant locations, ensuring structural fidelity, while maintaining the cultural authority of Senior Cultural Health Facilitators. In each study site the program was named in the local language: the ‘Babadhaal Cultural Health Program’ in Yuin-Djirringanj (South Coast study site), after a medicinal food plant. In the Northwestern study site the program was named the ‘Dhalbin-baa Cultural Health Program’, meaning ‘medicine time and place’ in Gamilaraay.

Participants are offered approximately 112 hours of contact over the 8-week program through activities in both community settings, cultural landscapes, and on-Country locations. Each 8-week program comprises six core components: (1) a welcome to Country, smoking ceremony, and introductory yarning circle; (2) five Indigenous language sessions delivered in either Gamilaraay or Yuin-Djirringanj; (3) a cultural medicines workshop and yarning circle; (4) a cultural foods workshop and yarning circle; (5) a four-day cultural camp on Country; and (6) a concluding reflective yarning circle.

Yarning circles provide opportunities for participants to reflect on their cultural journeys, aspirations and experiences within culturally safe, gender-appropriate spaces. Yarning circles are culturally grounded group conversations, that facilitate storytelling, knowledge sharing and relationship-building in accordance with Indigenous cultural protocols.^28^ Indigenous language sessions aim to strengthen language knowledge and use, recognising language as a key determinant of cultural identity, belonging and SEWB. Cultural medicines and foods workshops provide experiential learning through identification, preparation and use of Yuin, Yuwaalaraay and Gamilaraay traditional medicines and foods, strengthening cultural knowledge, intergenerational sharing, and reciprocal relationships with Country. The cultural camp on Country integrates all program elements through storytelling, language, cultural practices, and sensory engagement with Country and cultural landscapes.

### 2.9 Comparison

The active phase of the program will be delivered to each cluster at staggered intervals ( [**Figure 1**), with clusters yet to receive the program serving as controls at each timepoint.

### 2.10 Study outcome measures

A literature review identified psychometrically validated cultural health and SEWB measures appropriate for Indigenous people. Potentially suitable measures, alongside survey items developed in our previous study^8^ were reviewed during three collaborative workshops with cultural knowledge holders [BLINDED] and the research team. Items from culturally centred measures in Australian^29^ and North American contexts^30,31^ were explored for adaptability. While some were relevant to cultural health, their suitability for assessing change over time in an intervention setting was limited.

Cultural knowledge holders [BLINDED] proposed developing a measure to address this gap and enable psychometrically robust assessment of cultural health. The Gaawaadhi Gadudha Cultural Health Measure (GG-CHM) was developed, piloted and validated (published elsewhere),^22^ with guidance from the team’s psychometrics expert [BLINDED]. The GG-CHM includes three scales (1) importance of culture to one’s sense of health and wellbeing, (2) cultural knowledge, and (3) time spent practising culture. Each scale contains ten items covering identity, cultural knowledge holders, language, Country, traditional medicine, law/lore, cultural practice, bush tucker (cultural foods), Mob (family/kin), and ancestors.^22^ Twelve SEWB measures were identified and reviewed by cultural knowledge holders and the broader research team. Three were selected based on their cultural relevance to the study sites, and suitability for measuring change over time within a SW-CRT design. The final outcome measures are listed in **Error! Reference source not found.**.

### 2.11 Sample size and power analysis

A prospective power analysis determined that four clusters (two per study site) required a minimum sample of 120 participants (30 per cluster) to evaluate program effectiveness. The trial is powered (94.9–95.4%) to detect a mean difference of 12.3 points on the GG-CHM knowledge subscale (approximately 1 SD; pilot SD = 12.6) and 14.2 points on the GG-CHM practice subscale (approximately 1 SD; pilot SD = 14.5), assuming a 75% retention rate at the primary post-program endpoint, an inter-cluster correlation coefficient of 0.05, block exchangeable correlation structure, and Bonferroni-adjusted significance level (for two primary outcomes) of α=0.025.

The trial adopts an open cohort design to accommodate recruitment shortfalls and participant attrition. While recruitment and random allocation of participants will occur prior to program commencement wherever possible, additional participants may be recruited into existing clusters to maintain cluster size (maximum n=36 per cluster). These participants will complete all subsequent assessments, and analyses will distinguish between the randomised cohort and the full cohort, including those recruited after randomisation.

### 2.12 Data analysis

Trial data will be analysed in accordance with a pre-registered statistical analysis plan (ACTRN12625000498493). Reporting will follow the CONSORT extension for SW-CRT.^32^ Study data will be exported from Qualtrics and analysed using R. Participant flow, withdrawals, and losses to follow-up will be reported using a CONSORT flow diagram. Missing data will be treated using multiple imputation with chained equations, with two-fold fully conditional specification using the *mice* package in R. Primary and secondary outcomes will be analysed at the individual participant level using linear mixed-effects models to estimate the average treatment effect while accounting for repeated measurements over time and clustering within study clusters. Models will include fixed effects for cluster and study period relative to program delivery, with a participant random effect. Linear contrasts will be tested between combined pre-program and cluster-specific post-program timepoints, with two-tailed statistical tests and a significance threshold reduced to p<0.025 following Bonferroni adjustment for the two primary outcomes. If substantial temporal trends are present, calendar time will be included as an additional fixed effect. Depending on the covariance structure, Satterthwaite or Kenward-Roger corrections will be applied to account for the low number of clusters.^33,34^ If model convergence cannot be achieved, generalised estimating equations will be used as an alternative analytical approach. Analyses will be undertaken by an investigator blinded to participant allocation. The primary analysis will follow an intention to treat approach. Secondary analyses will investigate the primary outcomes from a ‘per protocol’ perspective (including program attendance) and examine program effects on psychological distress (Kessler-5), depressive symptoms (PHQ-9), and social and emotional empowerment (GEM/CORE-12) using the same modelling approach. Additional secondary analyses will assess sustained program effects by incorporating all post-program follow-up assessments. Baseline participant characteristics will be summarised descriptively, and meaningful baseline differences between the randomised cohort and participants recruited after randomisation will be adjusted for in multivariable models where appropriate.

### 2.13 Qualitative data collection & analysis

Yarning circles facilitated by Cultural Health Facilitators in accordance with local cultural protocols, will occur at four time points for each cluster (introduction, medicine week, food week, conclusion). With participant consent, yarning circles will be audio-recorded, transcribed and inductively analysed to explore participants’ experiences and perceived changes in cultural health. Data will be interpreted collaboratively with cultural knowledge holders to ensure cultural governance and integrity.

### 2.14 Process evaluation

A mixed-methods process evaluation will examine implementation, fidelity, acceptability and contextual factors influencing delivery of the cultural health and traditional healing program. Guided by the Consolidated Framework for Implementation Research (CFIR 2.0)^35^, the evaluation will explore implementation determinants across five domains: intervention characteristics, outer setting, inner setting, characteristics of individuals, and implementation process. Data will be collected from program participants, cultural health facilitators, ACCHS partner representatives, and the research team. Data collection instruments, their purpose, timing and alignment with CFIR domains are outlined in Table 4, with detailed procedures described in Supplementary B. Findings will be integrated across data sources and mapped to CFIR domains to identify barriers, enablers, and opportunities for implementation and sustainability. Qualitative data will be analysed thematically using a CFIR-informed coding framework. Quantitative process indicators (e.g. recruitment yield, implementation fidelity) will be summarised descriptively to examine variation across sites and clusters. Triangulation will identify convergence and divergence between data sources.

**Table 4:** Process evaluation data collection instruments and procedures guided by CFIR 2.0 domains.

| **Instrument/data source** | **Purpose and information collected** | **CFIR 2.0 domain(s)** | **Timing and respondents** |
|---|---|---|---|
| Implementation readiness audit | Assess organisational and operational preparedness, including resources, coordination and delivery arrangements. | Inner Setting; Implementation Process | Pre-implementation; study officer and implementation team; each cluster |
| Recruitment monitoring records | Document recruitment pathways, screening, consent, recruitment yield, timing and dropout. | Implementation Process; Outer Setting | Throughout recruitment; study officer and implementation team; each cluster |
| Fidelity monitoring checklists | Assess adherence to planned program components, including variations and adaptations in delivery. | Implementation Process; Innovation | During implementation; evaluation officer and implementation team; each cluster |
| Attendance records | Monitor participant engagement and attendance across program activities. | Implementation Process; Individuals | Collected for all participants in each cluster |
| Structured observations | Document recruitment and delivery processes, contextual influences and variations in implementation. | Inner Setting; Outer Setting; Implementation Process | During programming; selected activities in each cluster |
| Participant survey feedback items | Explore participant expectations, experiences, perceived acceptability and contextual fit of the program. | Individuals; Innovation | Trial Surveys 1 and 6; program participants |
| Post-program interviews/yarns | Explore practitioner and where appropriate partner (e.g. ACCH) experiences, implementation challenges, adaptations and enabling factors. | Individuals; Inner Setting; Implementation Process | Post-program for each of four clusters; interview with cultural health practitioners, implementation team and (where appropriate) ACCHO representatives (n=3-5) |
| End-of-trial debrief | Examine cross-cluster experiences, broader implementation influences, sustainability and opportunities for scale-up. | Inner Setting; Outer Setting; Implementation Process | End of trial; implementation team and relevant stakeholders |

## 3. Discussion

RCTs provide strong evidence for estimating the causal effects of interventions under specified conditions,^36^ although their relevance to policy and practice depends on context, implementation, feasibility, equity and complementary forms of evidence.^37,38^ A recent systematic review^14^ of RCTs in Indigenous health identified 17 studies all of which had a biomedical or disease centred intervention. No RCTs testing or evaluating culture-as-intervention^31,39^ (the intentional use of Indigenous cultural knowledge, values, practices and ways of being as the active therapeutic basis of an intervention)^31^ were identified.^14^ The Gaawaadhi Gadudha Trial is a novel, evidence-informed, co-designed cultural health program governed and delivered by respected Indigenous cultural knowledge holders.

### 3.1 Strengths and limitations

To our knowledge, the Gaawaadhi Gadudha Trial is the first RCT of an Indigenous cultural health intervention, that centres cultural knowledge, practice and relationships between people and Country as primary, rather than distal determinants of Indigenous health and wellbeing. The trial critically engages with Western paradigms of evidence generation, by exploring possibilities and limitations of integrating RCT methodologies with Indigenous ways of being, knowing and doing, while respecting the epistemological integrity and methodological rigour of both approaches.^14^ The pragmatic delivery of the program through place-based Cultural Health Providers and ACCHS, mainstream health services, and community partnerships, alongside an embedded mixed-methods process evaluation, is expected to test and inform translation, scalability and sustainability. Use of the GG-CHM also addresses a measurement gap by enabling culturally grounded assessment of changes in Indigenous cultural health.^22^

Despite these strengths, the study has several limitations. Substantial program commitments may affect recruitment and retention among participants with competing family, employment or community responsibilities. These demands may also limit replication of the program in other settings, although this will be explored through the process evaluation. The SW-CRT methods require all clusters to be recruited before any participant receives the program. This will create longer waiting periods for later clusters, potentially affecting participant retention. The trial includes only four clusters and four implementation sequences, which may reduce statistical precision and limit the ability to fully account for between-cluster variability.^34,40^ To address this, analyses will apply small-sample corrections appropriate for stepped-wedge cluster randomised trials. Finally, the program is intentionally place-based, with content determined by the languages, cultural protocols and knowledges of Yuwaalaraay, Gamilaraay and Yuin-Djirringanj cultural knowledge holders. While this may limit direct transferability of program activities to other Indigenous nation groups, the underlying cultural governance approach, co-design and knowledge holder-led delivery are designed for adaptation.

### 3.2 Conclusions

The Gaawaadhi Gadudha Trial will contribute evidence supporting culture-as-intervention, and cultural health programs, while providing an example of how culturally governed RCTs can maintain both scientific rigour and cultural integrity.

## Data Availability

All data produced in the present study are available upon reasonable request to the authors

## Funding statement

This study was funded by the Australian Government’s Medical Research Future Fund (MRF2025330).

## Competing interests statement

None declared.

## Author Statement

AY – Conceptualisation; Methodology; Validation; Resources; Writing – Original draft; Writing – Reviewing and editing Supervision;

ABZ – Methodology; Writing - reviewing and editing

BB-Methodology; Resources; Writing – Reviewing and editing

BJB – Editing and reviewing

CS – Methodology; Writing – Original draft, Writing – Reviewing and editing

JK – Writing – Reviewing and editing, evaluation methodology.

MO - Conceptualisation; Methodology; Writing – Reviewing and editing

MR – Methodology; Writing – Reviewing and editing

NPW - Writing – Reviewing and editing

SMT – Writing – Reviewing and editing, evaluation methodology

TF - Conceptualisation; Methodology; Writing – Reviewing and editing

WF - Conceptualisation; Methodology; Writing – Reviewing and editing

## Acknowledgements

The authors acknowledge and thank members of the Gaawaadhi Gadudha Research Collaborative and broader research and implementation team who are not listed as co-authors, for their valuable contributions to the development and delivery of the trial.

## Notes

### Competing Interest Statement

The authors have declared no competing interest.

### Clinical Trial

ACTRN12625000498493

### Author Declarations

The Human Research Ethics Committee of the Aboriginal Health and Medical Research Council of New South Wales gave ethical approval for this work (Reference: 2257/24).

