## Supplementary B for "Protocol for a stepped-wedge cluster randomised controlled trial and process evaluation of a co-designed cultural health program for Indigenous adults in New South Wales, Australia"

### **Supplementary B: Process evaluation: data collection instruments and procedures**

#### Overview

The mixed-methods process evaluation will examine the recruitment, implementation and contextual processes associated with delivery of the cultural health and traditional healing program across four trial clusters and two sites. Guided by the Consolidated Framework for Implementation Research (CFIR 2.0), the evaluation will draw on quantitative implementation monitoring, qualitative interviews and reflections, structured observations, and documentary evidence. Data collection will be undertaken alongside trial implementation, with cluster-specific activities repeated across the four implementation cycles and trial-wide activities conducted once.

Notably, CFIR domains are used here to guide inquiry, rather than function as rigid categories. The table indicates which domains each instrument is primarily expected to inform, but the qualitative analysis should remain open to relationships across domains and findings not readily accommodated by CFIR. This is important for understanding how cultural governance, organisational arrangements and individual experiences interact to influence implementation.

#### Cluster-specific data collection

**Implementation readiness audits:** An implementation readiness audit will be undertaken for each cluster to assess organisational and operational preparedness for program delivery. The audit will document arrangements established to support implementation, including relevant recruitment, coordination and delivery processes. Information will be collected by the study officer in collaboration with the implementation team.

**Program fidelity and attendance monitoring:** Fidelity monitoring checklists will assess the extent to which program activities are delivered in accordance with the implementation plan, including documented variations and adaptations. Attendance logs will record participant engagement across program activities. Together, these instruments will provide descriptive indicators of implementation fidelity and participation, allowing comparison across clusters.

**Structured observations:** Structured observations of selected recruitment and program delivery activities will be undertaken during the program, in 3-4 of the activities per cluster. Observations will document implementation processes, contextual influences and variations in delivery between clusters, providing an additional source of evidence against which monitoring records and stakeholder accounts can be compared.

For the purpose of this evaluation, the distinction between program fidelity and cultural integrity will be explicit. While the program fidelity checklist is framed primarily around adherence to the implementation plan, observations will consider whether adaptations, where made, were culturally informed and consistent with the underlying principles of the intervention. This will allow the process evaluation to investigate if there was variance in delivery, but also why it varied and whether such variation preserved or challenged the intervention's cultural integrity.

**Post-program interviews and yarns:** Semi-structured interviews or yarns will be conducted following program delivery with members of the implementation team, cultural health practitioners and where appropriate Aboriginal Community Controlled Health Services (ACCHS) representatives (i.e. where they were actively involved in recruitment and implementation). These discussions will explore experiences of program delivery, adaptations, organisational and interpersonal influences, implementation challenges and enabling factors. Purposive sampling will seek perspectives across sites, clusters and implementation roles.

#### Trial-wide data collection

**Recruitment monitoring:** Recruitment records will be used to assess participant recruitment and engagement pathways, including those facilitated through ACCHSs and the Cultural Governance Group's networks. Quantitative indicators will include recruitment yield, time to recruitment, screening and consent processes, and participant dropout. These data will be used to assess recruitment feasibility and identify variation between clusters.

**Participant feedback:** Process evaluation items will be incorporated into existing trial participant surveys (Surveys 1 and 6). These items will capture participants' experiences of the cultural health program, including their expectations, perceptions of program relevance and contextual fit. Feedback will contribute to understanding program acceptability and participants' experiences of implementation.

**End-of-trial stakeholder debrief:** A facilitated debrief workshop or group discussion will be conducted with the implementation team and relevant stakeholders at the conclusion of the trial. This activity will examine experiences across implementation cycles, broader organisational and contextual influences, and considerations for program sustainability, adaptation and potential scale-up.

**Documentary and contextual review:** Implementation planning materials, communications logs, meeting minutes, recruitment records, relevant policy documents and media reports will be reviewed to identify organisational, policy and broader contextual factors influencing implementation. These materials will provide contextual information to support interpretation of cluster-specific findings.

**Data analysis and integration**

Quantitative process indicators, including recruitment yield, recruitment timing, attendance, dropout and implementation fidelity, will be summarised descriptively to assess implementation patterns and variation across sites and clusters. Qualitative data from interviews, yarns, practitioner reflections, observations and debrief discussions will be analysed thematically using a CFIR-informed coding framework. Relevant findings will be mapped to the five CFIR domains: innovation characteristics, outer setting, inner setting, characteristics of individuals and implementation process.

Findings will be triangulated across data sources to identify convergence, divergence and potential explanations for differences in implementation experiences and fidelity. Process evaluation findings will subsequently be considered alongside trial outcomes to inform interpretation of program effectiveness, implementation feasibility and opportunities for refinement and sustainability. Cultural safety principles will guide data collection, analysis, interpretation and reporting. Separate informed consent will be sought for interviews and reflective activities not covered by the main trial consent procedures.
